# A scan of exonic rare germline risk variants in Erdheim-Chester disease

**DOI:** 10.64898/2026.12.10.26369481

**Authors:** Diego Baquero-Perez, David Jaspez, Rafaela González-Montelongo, Adrián Muñoz-Barrera, Luis A. Rubio-Rodríguez, Jose M. Lorenzo-Salazar, Javier Martinez-Lopez, Nora Rodriguez-Garcia, Almudena Corrales, Tamara Hernandez-Beeftink, Marialbert Acosta-Herrera, Martin Kerick, Eli L. Diamond, Ronald S. Go, Matthew J. Koster, Kevin O’Brien, Matthew Collin, Lorenzo Dagna, Corrado Campochiaro, Alessandro Tomelleri, Zahir Amoura, Fleur Cohen-Aubart, Francesco Pegoraro, Matthias Papo, Julien Haroche, Augusto Vaglio, Javier Martin, Carlos Flores

## Abstract

**Background:** Erdheim-Chester disease (ECD) is a rare multisystem histiocytic neoplasm associated with inflammatory manifestations. Approximately 80% of patients exhibit somatic mutations, mainly in genes of the MAPK pathway; however, the contribution of germline variants to ECD predisposition remains largely unknown. We aimed to identify novel genes associated with germline risk in ECD.

**Methods:** Whole-exome of a cohort of 274 patients with a confirmed diagnosis of ECD were obtained using the Illumina NovaSeq 6000 platform, generating 100 bp paired-end reads. Variant calling was performed using BWA-GATK v3.8. Case-Only Burden Test (COBT) was applied to assess the accumulation of rare missense variants per gene, considering *p*<2.5×10^-6^ as exome-wide significant and *p*<2.5×10^-5^ as suggestive threshold. Prioritized genes were further assessed in sensitivity analyses and annotated with phenotype-to-gene and functional evidence, including rare-disease links, molecular interactions with known ECD genes, Exomiser prioritization, and variant pathogenicity scores.

**Results:** Two genes reached exome-wide significance (*TCF7L2*, *p*=4.13×10^-7^; *SPRY4*, *p*=9.86×10^-7^), and five additional genes reached suggestive significance (*SYT15*, *TREM2*, *CYP2D6*, *KRTAP4-11*, and *STPG1*). *SPRY4* showed the most robust signal across sensitivity analyses and one of the strongest convergent biological evidence supported by phenotype-to-gene and variant-level annotations.

**Conclusion:** We prioritized *SPRY4*, which encodes a negative regulator of the MAPK signaling pathway centrally involved in ECD, as a potential new susceptibility gene for ECD.

## Introduction

Erdheim-Chester disease (ECD) is a rare multisystem histiocytic disease associated with neoplasm and systemic inflammatory manifestations of unknown etiology (Haroche et al., 2020; Chaudhary et al., 2025). ECD commonly affects middle-aged male adults, although pediatric cases have also been described (Goyal et al., 2020). Clinical and radiological manifestations commonly involve the long bones, central nervous system, endocrine system, heart, large vessels, and lungs (Pegoraro et al., 2020, 2026). This, together with variability in organ involvement and disease severity, as well as recommendations for lesional tissue biopsy and laboratory investigations, makes the diagnosis of ECD challenging (Goyal et al., 2020). Disease aggressiveness and prognosis are also highly variable (Pegoraro et al. 2026). A large cohort study reported 5-year overall survival rates of approximately 80% and median survival exceeding 13 years (Cohen-Aubart et al., 2018). Current therapies target the immune response (interferon-alpha, anti-cytokine and mTOR inhibitors, among others) and the MAPK pathway (BRAF and MEK inhibitors) (Pegoraro et al. 2026). MAPK inhibition is particularly relevant because recurrent somatic mutations in *BRAF*, *MEK1*, and other MAPK-ERK and PI3K-AKT genes lead to constitutive pathway activation in many patients (Haroche et al., 2020; Kulkarni et al., 2024). Despite recent advances in understanding the underlying biology and treatment landscape, further effort is required to identify accessible biomarkers and develop new therapies.

Genetic studies are key to improving our understanding of disease pathogenesis, enhancing diagnosis, and guiding the development of novel therapies, providing one of the first targets for precision molecular therapies in ECD (Goyal et al., 2020). To identify potential germline genetic variation affecting ECD risk, a first genome-wide association study (GWAS) was recently conducted in 255 ECD cases (nearly 20% of global cases with ECD) and 7,471 controls of European genetic ancestry (Martínez-López et al., 2024). This constitutes the only GWAS completed to date in ECD and identified common risk variants with allele frequency (AF)>10% near the *SETBP1* gene, implicating dysregulated myeloid cell biology in ECD susceptibility. However, common variants identified through GWAS tend to associate with milder effect sizes and can be difficult to map to effector genes (Tam et al., 2019). In contrast, rare variants (AF<1%) may have larger per-allele effect sizes and may facilitate the identification of candidate causal genes (Schoech et al., 2019; Fiziev et al., 2023). Whole-exome sequencing (WES) allows screening of the genomic regions enriched for disease-causing variation (i.e., exons) and the detection of variants across a frequency spectrum not typically covered by common genotyping platforms (McMahon et al., 2021), making it a powerful orthogonal strategy to complement prior GWAS findings. Here, we aimed to identify novel germline genetic variants associated with ECD risk by leveraging an orthogonal rare-variation approach using WES data.

## Methods

### Study patients

DNA samples from peripheral blood were analyzed from 274 patients with ECD of European ancestry. Patients were recruited from four countries (Italy, France, the United Kingdom and the United States) and were assessed elsewhere as part of the previous GWAS (Martínez-López et al., 2024).

### DNA sequencing, variant identification, filtering and annotation

Libraries were prepared using the Illumina DNA Prep with Enrichment kit (Illumina Inc., San Diego, CA) and sequencing was performed using a NovaSeq 6000 Sequencing System (Illumina, Inc.) at Instituto Tecnológico y de Energías Renovables (ITER, Santa Cruz de Tenerife, Spain). Variant identification was conducted with an in-house bioinformatics pipeline based on BWA-MEM and GATK v3.8 using the GRCh37/hg19 human reference genome. Variants and genes passing different quality controls were annotated for gene elements (gene symbol, consequence type, rsID, Ensembl Gene ID and HGVS nomenclature), population allele frequency (gnomAD v4.1) and pathogenic potential (CADD, SIFT, PolyPhen, MutationTaster, ClinVar, and AlphaMissense) using Variant Effect Predictor v115 (see Supplementary Methods for details). We used Somalier (Pedersen et al., 2020) to confirm the inclusion of 274 independent patients by comparing paired genotype information extracted directly from sequencing against the SNP array genotype data generated in the prior GWAS (Martínez-López et al., 2024). In this cohort, a total of 13,438 genes harbored at least one qualifying variant, of which 10,965 contained at least one missense variant. Further details are provided in the Supplementary Methods.

### Rare-variant gene-based association testing

Case-Only Burden Test (COBT) (Favier et al., 2026) was applied following the authors’ recommendations to assess the accumulation of rare missense variants per gene (see Supplementary Methods). COBT is a parametric collapsing method for case-only designs that models the observed count of rare variants (AF≤1%) per gene against an expected count derived from gnomAD exomes v2.1.1 using a Poisson test (Favier et al., 2026). We used the λ parameter and quantile-quantile (QQ) plots to assess inflation of results. A standard exome-wide statistical threshold of *p*<2.5×10^-6^ was used to declare statistical significance assuming 20,000 genes. Suggestive significance was declared for genes at *p*<2.5×10^-5^.

### Assessing the robustness of gene-based associations

Two complementary analyses were performed to assess robustness of COBT prioritized genes:

a. A null COBT comparison based on the accumulation of rare synonymous variants on tested genes to exclude the possibility of residual genetic structure.
b. An orthogonal comparison based on independent public data from controls using the SVD-based Control Repository (SCoRe) (Artomov et al., 2024) to automatically select exome data from genetic ancestry-matched individuals. This was only possible when missense variants were annotated in the prioritized genes among the selected controls. A gene-level burden test was performed using Fisher’s exact test under a heterozygous model as suggested by the authors (see Supplementary Methods).

### Experimental and trait-association annotations of prioritized genes

The prioritized genes were annotated across multiple functional and phenotypic dimensions, including: (i) gene-to-phenotype associations (based on Orphanet Rare Diseases and Mouse Knockout (KO)); (ii) previously published molecular findings in ECD (based on GWAS, molecular interactions with known ECD genes based on STRING connections, and RNA-seq transcriptomics data); and (iii) the predicted pathogenic potential of the rare variants found in the ECD cohort (through variant prioritization by Exomiser and the integration of five damaging prediction criteria of the missense variants found) (see Supplementary Methods).

Additional gene- and variant-level annotations, including the Gene Damage Index (GDI), tissue expression enrichment, druggability, population allele frequency, ClinVar classifications, and the predicted amino acid change were collected but not used for the biological prioritization of the genes (see Supplementary Methods).

## Results

COBT association analysis showed no evidence of inflation for either missense or synonymous variants (λ=1 in both cases; **Figure S1**). Two genes, *TCF7L2* and *SPRY4*, reached exome-wide significance, and five additional genes reached suggestive significance (**Figure 1**; **Table 1**). The null model based on the burden of synonymous variants in the prioritized genes showed no evidence of residual structure. Statistical support from independent testing of the burden of missense variants in ECD compared to public genetic-ancestry matched controls was only obtained for *SPRY4* and *SYT15*. None of the genes previously associated with ECD through somatic variation showed a statistically significant burden of rare missense variants in the study (**Supplementary Table S1**).

**Figure 1.**
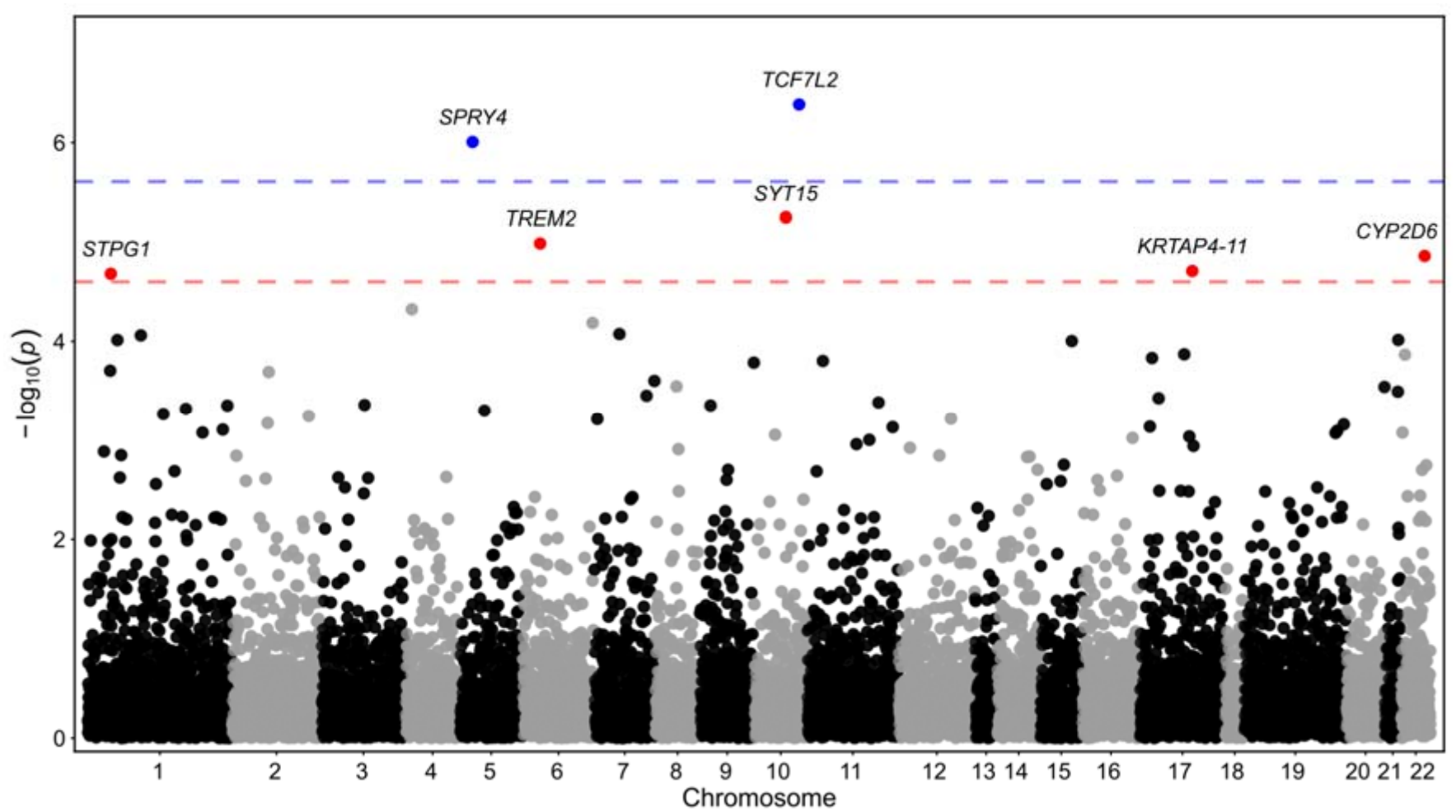
Manhattan plot of the gene-based burden analysis of rare missense variants in Erdheim-Chester disease. Genes are ordered by chromosomal position along the x-axis, and the y-axis shows −log_10_(*p*). The red dashed line indicates the suggestive significance threshold (*p*=2.5×10^-5^), whereas the blue dashed line indicates the exome-wide significance threshold (*p*=2.5×10^-6^). Genes exceeding the suggestive threshold are highlighted in red, and those exceeding the exome-wide threshold are highlighted in blue. The prioritized genes are labelled.

**Table 1.** Gene burden association results (p-values) of rare variants in Erdheim-Chester disease. A null model testing synonymous variants are also included in the association results and an orthogonal approach comparing the burden of missense variants in ECD cases against public genetic ancestry-matched controls.

| Gene | Missense (COBT) | Synonymous (COBT) | Missense compared to ancestry-matched controls (SCoRe) |
|---|---|---|---|
| *TCF7L2\** | 4.13×10<sup>-7</sup> | 0.689 | NA |
| *SPRY4\** | 9.86×10<sup>-7</sup> | 0.081 | 2.11×10<sup>-3</sup> |
| *SYT15* | 5.64×10<sup>-6</sup> | 0.492 | 2.18×10<sup>-4</sup> |
| *TREM2* | 1.03×10<sup>-5</sup> | 0.254 | 1.000 |
| *CYP2D6* | 1.37×10<sup>-5</sup> | 0.198 | NA |
| *KRTAP4-11* | 1.94×10<sup>-5</sup> | 0.561 | NA |
| *STPG1* | 2.08×10<sup>-5</sup> | 0.717 | 0.185 |

\*Exome-wide significant (*p*<2.5×10<sup>-6</sup>); the remaining genes reached suggestive significance (*p*<2.5×10<sup>-5</sup>). COBT p-values were obtained with a Poisson test, SCoRe p-values were obtained with Fisher's exact test.
NA: no results were returned for the gene as no missense variants were annotated in the selected ancestry-matched controls from the public repository.

### Functional annotations and trait associations of prioritized genes

*TCF7L2* and *SPRY4* showed the highest level of supporting biological evidence among all prioritized genes (**Figure 2**). For *TCF7L2*, mouse KO models displayed increased bone mineral content and density, and the gene also prioritized by evidence from GWAS-based annotation, transcriptomic annotation, and molecular interactions with the ECD-associated gene *TP53*. *SPRY4* was linked to other rare diseases according to the Human Phenotype Ontology (HPO) terms, most notably with normosmic congenital hypogonadotropic hypogonadism, and has known molecular interactions with proteins encoded by three well known ECD-associated genes (*CBL, KRAS, NRAS,* and *TP53*). *SPRY4* was also prioritized through phenotype-driven analysis using Exomiser, ranking among the top five genes in at least one patient of the cohort. These findings, alongside the genetic evidence from the ECD cohort, contributed to an integrated pathogenicity score of 3 out of 5 for *SPRY4*.

**Figure 2.**
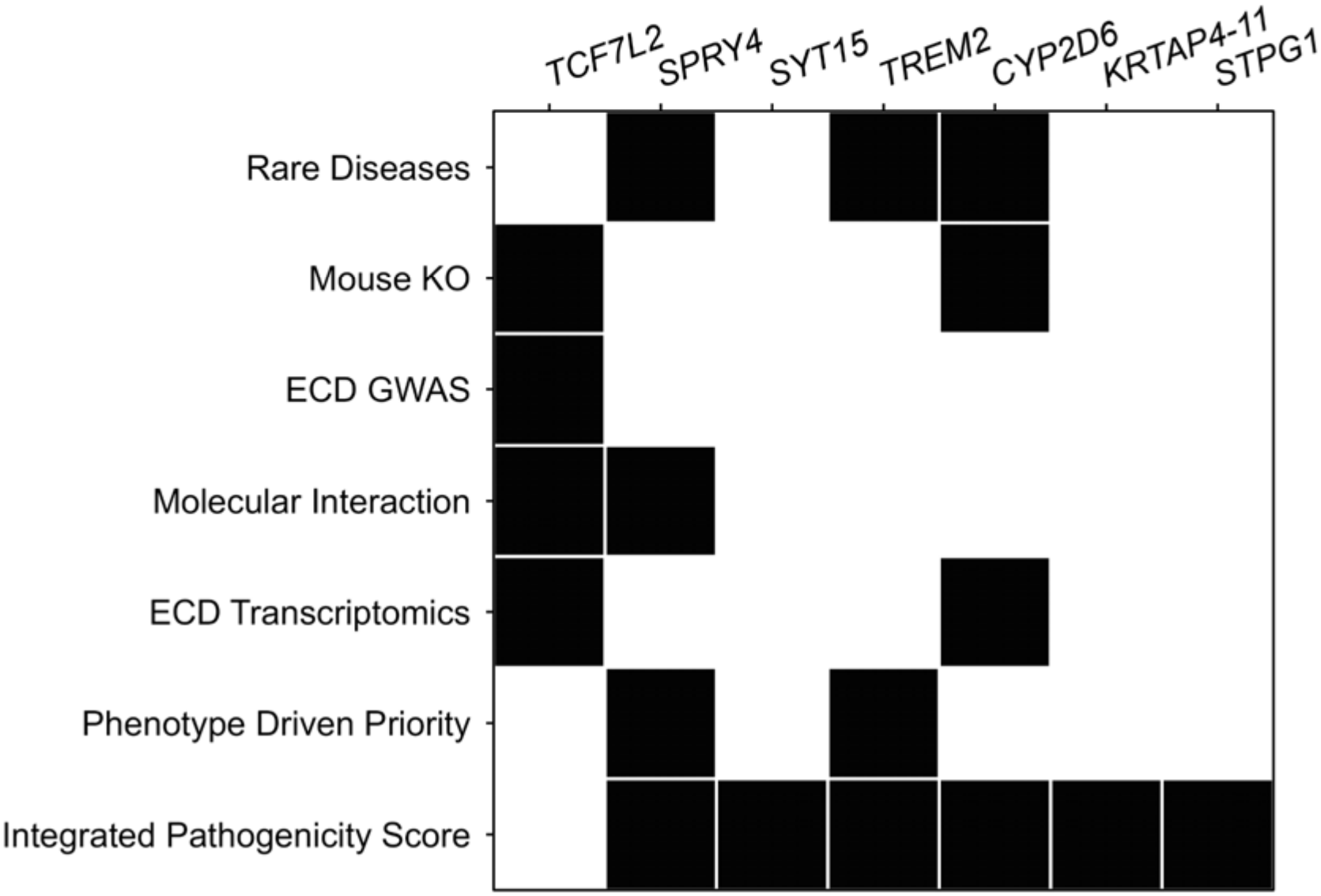
Experimental annotations and trait associations of prioritized genes. Annotations include gene-to-phenotype associations (rare diseases and mouse KO models), previously published molecular findings in Erdheim-Chester disease (GWAS, molecular interactions with STRING, and transcriptomics), and the predicted pathogenicity of the rare variants found (Exomiser phenotype-driven prioritization findings and integrated pathogenicity scores for missense variants). Black boxes indicate positive findings. See Supplementary Methods for definitions on each case.

Two additional prioritized genes, *CYP2D6* and *TREM2*, showed gene-to-phenotype links, including rare-disease associations for *CYP2D6* (renal tubular dysgenesis) and *TREM2* (cystic fibrosis). *CYP2D6* also shared a phenotype with mouse KO models (abnormal skin morphology) and was the only prioritized gene to overlap with previously published molecular findings, although this support was limited to transcriptomic observations. Regarding predicted pathogenicity potential, *TREM2* achieved positive Exomiser phenotype-driven prioritization scores (ranking first among the prioritized genes) as well as positive integrated pathogenicity scores. Four other genes, *SYT15*, *CYP2D6*, *KRTAP4-11,* and *STPG1*, yielded positive integrated pathogenicity scores without Exomiser support. The detailed gene- and variant-level annotations are provided in more detail in **Supplementary Table S2** and **Table S3**.

## Discussion

This study represents the first analysis of rare germline variation in ECD patients. Unlike prior GWAS-based findings, which typically identify common variants with modest effect sizes and unclear effector genes, this WES-based case-only design used rare coding variants to capture larger effect sizes with more direct gene-to-disease links (Cirulli and Goldstein 2010), an approach well-suited to ultra-rare diseases lacking matched controls. The analysis identified two exome-wide significant genes (*TCF7L2* and *SPRY4*) and five suggestive genes (*SYT15*, *TREM2*, *CYP2D6*, *KRTAP4-11*, and *STPG1*). *TCF7L2* and *SPRY4* received the strongest overall support, combining exome-wide significant associations with supporting biological evidence. *SPRY4* additionally showed a nominally significant association in sensitivity analysis using ancestry-matched public controls, providing further statistical support for its prioritization for functional follow-up.

*SPRY4* (Sprouty4), expressed in several tissues albeit preferentially in lungs and arteries, encodes an intracellular negative-feedback regulator of growth factor-induced RAS-MAPK/ERK signaling. It modulates cellular proliferation, survival and differentiation by limiting the amplitude or duration of signaling through the RAS-RAF-MEK-ERK cascade, which includes *BRAF*. Its role is therefore best understood as context-dependent regulation of signaling rather than a uniform effect on inflammation or apoptosis (Lake et al., 2016; Pan et al., 2024). Combined suppression of *SPRY4*, *NF1*, and *p53* in mice increased RAS signaling and drove acute myeloid leukemia (Zhao et al., 2015). While there is no evidence supporting that SPRY4 directly inhibits constitutively active *BRAF*, it has been shown that SPRY2 inhibitory effects on MAPK signaling depended on the *BRAF* mutational context (Tsavachidou et al., 2004). *SPRY4* also had a low GDI (2.31), indicating population-level intolerance to variation. We therefore hypothesize that certain germline *SPRY4* variants could alter receptor-dependent MAPK signaling in susceptible myeloid cells and contribute to ECD susceptibility. The direction of effect of such variants and their interaction with somatic MAPK-pathway alterations will require independent functional investigation.

The transcription factor 7-like 2 (*TCF7L2*), the other exome-wide significant gene, also accumulated diverse convergent multi-source evidence. It encodes a transcriptional effector of canonical Wnt/β-catenin signaling, involved in the inhibition of monocyte-to-macrophage differentiation by antagonizing PU.1-dependent transcription and repressing *EGR2*, a regulator of macrophage maturation (Sheng et al., 2016). Functional cross-talk between p53 and TCF7L2-dependent transcription has been described in experimental cancer models. In particular, mutations in p53 suppress TCF4/TCF7L2 binding to chromatin and reduced Wnt-dependent transcription in intestinal cancer models, although these effects depended on the biological context (Kadosh et al., 2020; Xiao et al., 2022). The transcriptomic downregulation of *TCF7L2* observed among ECD patients compared to controls (Cerván-Martín et al., 2025) could therefore suggest altered regulation of myeloid differentiation despite *TCF7L2*-dependent transcription is influenced by other factors (Belluti et al., 2020; Takano and Higuchi, 2025). However, comparisons against public genetic ancestry-matched controls for *TCF7L2* were not possible in this study and, therefore, this association should be considered preliminary. Regarding the genes prioritized by reaching suggestive significance, *KRTAP4-11* and *STPG1* lacked supporting functional and phenotypic evidence, and no results were available from comparisons with ancestry-matched controls.

Nevertheless, *STPG1*, also known as *MAPO2*, has been implicated in apoptosis triggered by O^6^-methylguanine-induced DNA damage (Fujikane et al., 2012). STPG1 downregulation has been found in gastric cancer tissues and cell lines, where experimental overexpression reduced ERK phosphorylation and cancer-cell viability (Chen et al., 2022). *SYT15* also lacked functional and phenotypic support although it was supported by comparisons against genetic ancestry-matched controls. *CYP2D6* encodes a highly polymorphic drug-metabolizing enzyme, providing a potential metabolic rather than directly proliferative context for its association with ECD. Its observed upregulation among ECD patients compared to controls (Cerván-Martín et al., 2025) suggests an increased transcript abundance in peripheral blood but does not necessarily translate into increased enzymatic activity or a causal contribution to ECD. Although *CYP2D6* displayed associated phenotypic information, it exhibited a high GDI (11.26) ranking among the most polymorphic genes, which suggest that its signal may reflect the background mutation rate rather than disease relevance. In contrast, *TREM2* was supported by several sources of evidence and is a macrophage-restricted regulator of activation, phagocytosis, lipid metabolism, and inflammation (Wang et al., 2025). However, the comparison with ancestry-matched controls did not provide additional support for its association.

This study has several limitations. Although this cohort of ECD patients represents one of the largest WES datasets assembled for this rare disease, it remains modest in absolute terms for gene burden testing, especially when individual alleles are very rare or have modest effects. This reduces the statistical power required to detect associations driven by ultra-rare variants or small-effect genes and increases the likelihood that true associations were overlooked. Conversely, some prioritized genes, particularly those with suggestive significance and without support from comparisons against genetic ancestry-matched controls, may represent false-positive associations. Another limitation is that the primary analysis was not based on a conventional case–control burden test with individually available controls. This excluded regression-based modelling of potential confounders such as genetic ancestry, age, and sex, among others. Additionally, the clinical heterogeneity of ECD, together with possible incomplete penetrance may further obscure germline genetic signals, as patients carrying the same variant may present with divergent disease manifestations. Finally, despite the robustness of prioritized genes being assessed, the study lacks an independent ECD replication cohort to externally validate our findings.

## Conclusions

This study presents the first systematic rare-variant gene-burden analysis of germline risk in ECD using WES data. *SPRY4* emerged as the most compelling candidate for a germline susceptibility gene in ECD, supported by convergent evidence from statistical, functional, and phenotypic analyses. These results provide preliminary evidence of a germline contribution to ECD susceptibility. Functional validation of the variants identified in the prioritized genes and replication in independent ECD cohorts are needed to confirm these findings and assess their translational potential.

## Data Availability Statement

Whole-exome sequencing data will be available from EGA. Access to the raw genetic dataset is restricted to qualified researchers under institutional agreement to protect the privacy of the participants. Data access requests must be reviewed before release.

## Authors contribution

Conceptualization: M.A.H., J.M., and C.F. Patient recruitment, collection of biospecimen, and clinical data: E.L.D., R.S.G., M.J.K., K.O., M.C., L.D., C.C., A.T., Z.A., F.C.A., F.P., M.P., J.H., A.V., and J.M. Investigation: R.G.M., N.R.G., and A.C. Formal analysis: D.B.P., D.J., R.G.M., A.M.B., L.A.R.R., J.M.L.S., T.H.B., J.M.L., M.A.H., and M.K. Supervision: C.F. Writing-original draft: D.B.P., T.H.B., and C.F. Funding acquisition: T.H.B., and C.F. Visualization: D.B.P. Writing-review and editing: All the authors.

## Ethics

The study was approved by the CESREES Ethics Committee (approval no. 2814848) and by local committees and was conducted in accordance with The Code of Ethics of the World Medical Association (Declaration of Helsinki). Written informed consent was obtained from all participants.

## Declaration of generative AI and AI-assisted technologies in the manuscript preparation process

During the preparation of this work, the authors used ChatGPT (GPT-6 Astra, OpenAI) and Biomni (Phylo) to improve the English language, grammar, and readability of the manuscript, and to assist in writing and optimizing code. After using this tool/service, the authors reviewed and edited all AI-assisted text and code as needed and take full responsibility for the content of the published article.

## Supplementary material

### Supplementary Methods

#### DNA sequencing, variant identification, filtering and annotation

Libraries were prepared using the Illumina DNA Prep with Enrichment kit (Illumina Inc., San Diego, CA), following the methods described elsewhere (Alonso-González et al., 2025). Library fragment sizes were assessed using a 4200 TapeStation System (Agilent Technologies, Santa Clara, CA), and their library concentration was quantified using the Qubit dsDNA HS Assay (Thermo Fisher Scientific, Waltham, MA). Libraries were sequenced on a NovaSeq 6000 Sequencing System (Illumina, Inc.) with 100-bp paired-end reads with 1% of a PhiX Control v3 (Illumina, Inc.), to a theoretical mean depth of 100X.

Single nucleotide variants (SNVs) and small insertions and deletions (indels; <50 bp) were called per-sample with an in-house bioinformatics pipeline based on GATK HaplotypeCaller v3.8 (Poplin et al., 2017) using the GRCh37/hg19 human reference genome. Joint genotyping of all variants identified in the cohort was then conducted by merging per-sample gVCFs per chromosome with BCFtools v1.19, decomposing multiallelic sites, and concatenating across chromosomes. Variants were filtered with GATK Variant Quality Score Recalibration (VQSR), using truth sensitivity thresholds of 99.5% for SNVs and 99.0% for indels, and only variants with PASS status were retained. At the genotype level, genotypes were set to missing if read depth (DP) was <10, if they involved spanning-deletion (*) alleles, or if quality by depth (QD) was <2 at originally multiallelic sites. Finally, only variant sites with an allele count (AC) ≥1 were retained.

To reduce the effect of potential sequencing artifacts arising from misalignment near indels, additional quality control filters were applied at gene level. Genes were considered potentially affected by alignment artifacts if they satisfied more than one of the following criteria: (i) genes affected by three or more variants located within 2 bp distance; (ii) genes affected by three or more variants located within 10 bp distance and present in at least one patient; (iii) genes affected by two or more variants within 10 bp distance even when not found in the same patient but affecting at least 50% them; (iv) genes concentrating more than 15% of the variants identified in a particular patient in the cohort; (v) genes affected by a variant without a dbSNP identifier carried by three or more patients; (vi) genes affecting the same set of patients for at least two variants located within 10 bp; and (vii) genes affected by two or more variants identified at the same genomic position.

Variants that passed all quality controls steps were annotated with ANNOVAR v18.04.16 (Wang et al., 2010) and the Ensembl Variant Effect Predictor v115 (McLaren et al., 2016).

#### Rare-variant gene-based association testing

For the Case-Only Burden Test (COBT) (Favier et al., 2026), variants were retained for testing if they had a gnomAD global AF≤0.1% (variants absent from gnomAD were kept as ultra-rare) and a cohort AF≤1%. Analysis was restricted to APPRIS principal transcripts, and regions with insufficient coverage (<10X in ≥90% of individuals in both the patient cohort and gnomAD) were excluded. Genotype quality filters (mean GQ>20, mean DP>8, patient call rate ≥95%) and ENCODE blacklist region removal were applied. Genes from the exclusion list of Fuentes Fajardo et al. (2012) and genes with <25% transcript coverage were removed. A genomic control correction was applied to test results to adjust for residual population stratification (Devlin and Roeder 1999).

#### Robustness of gene-based associations by SCoRe

We used the *SVDFunctions* v1.2 R package (Artomov et al., 2024) to project the genotypes of ECD patients onto the Public Exome Basis (PEB) space, derived from the SVD-based Control Repository (SCoRe v.β) (Artomov et al., 2024) reference panel of 39,472 control exomes. Outlier samples were identified using Mahalanobis distance with a robust Minimum Covariance Determinant estimator (chi-squared threshold at α=0.0001, df=10, based on genetic principal components). This step flagged 17 ECD patients as outliers which were excluded, leaving 257 cases for this analysis. Data from 2,496 ancestry-matched controls from PEB were obtained, achieving a common-variant inflation factor λ=0.995 across the 4,690 variants used by *SVDFunctions* for matching. The same genotype call-rate and AF thresholds as in the main COBT analysis were applied.

#### Functional annotations and trait associations of prioritized genes

For the prioritized genes, we compiled annotations from multiple sources, grouped into three categories: (i) including gene-to-phenotype associations, (ii) information from previously published molecular findings in ECD, and (iii) the predicted pathogenic potential of the rare variants identified in the ECD cohort. The analytical approaches used for each category are described below.

##### Orphanet Rare Diseases

To assess the evidence phenotypically connecting ECD with rare diseases with shared overlapping clinical features, we queried Orphanet Mendelian rare disease gene annotations (Rath et al., 2012) for each of the prioritized genes. Results were then filtered by keyword-matching against Orphanet-derived HPO terms for ECD, retaining only associations whose disease name shared at least one relevant keyword. A list of phenotypically relevant Orphanet Mendelian rare disease associations per gene was obtained. We declared a positive finding when at least one rare disease association was identified for a given gene.

##### Mouse KO

To assess whether loss-of-function of the prioritized genes causes phenotypes consistent with ECD manifestations in a model organism, we queried the International Mouse Phenotyping Consortium (IMPC) database (Groza et al., 2023). The human genes were mapped to their mouse orthologs, the genotype–phenotype assertions were filtered at *p*<0.05, and the same HPO keyword filter described above was applied. A list of phenotypically relevant KO phenotypes per gene was obtained as a result. We declared a positive finding when at least one phenotype association was identified for a given gene.

##### ECD GWAS

We assessed the gene-level significance of SNP associations from the only GWAS available for ECD to date, which included 255 ECD patients and 7,471 healthy donors (Martínez-López et al., 2024). We annotated if there were SNPs surpassing a gene-level significance threshold that was calculated as follows. For each prioritized gene, chromosomal coordinates ± flanking 10 kb were retrieved. We used the Genetic type 1 Error Calculator v0.2 (GEC) (Li et al., 2012) to estimate the effective number of independent variants within each region, accounting for linkage disequilibrium (LD). This allowed us to derive gene-level significance thresholds that appropriately correct for multiple testing within each gene, calculated by dividing 0.05 by the effective number. GEC was run on the prioritized gene regions using the pre-phased haplotypes for European (EUR) populations from Phase 3 of the 1000 Genomes Project aligned to GRCh37 (The 1000 Genomes Project Consortium, 2015) as the LD reference panel. We declared a positive finding when at least one SNP surpassed the gene-level significance threshold for a given gene.

##### Molecular interactions

We queried the STRING database (v12.5) (Szklarczyk et al., 2023) to annotate whether prioritized genes accumulate evidence of molecular interactions with known ECD-associated genes. We restricted the annotations to those that had evidence of experimentally determined, thereby excluding interactions inferred solely from text mining or computational predictions. For each prioritized gene, we retrieved its highest experimentally determined interaction score against any of the 18 genes previously associated with ECD (*ALK, ARAF, ASXL1, BRAF, CALR, CBL, CSF1R, DNMT3A, JAK2, KRAS, MAP2K1, NRAS, PIK3CA, SETBP1, SRSF2, TET2, TP53 and ZRSR2*) (Ozkaya et al., 2018; Durham et al., 2019; Cohen-Aubart et al., 2021; Martínez-López et al., 2024; Pegoraro et al. 2026). We declared a positive finding when at least one interaction was identified with any of the 18 known ECD genes.

##### ECD Transcriptomics

The prioritized genes were annotated according to their differentially expressed result in peripheral blood transcriptomics comparing 66 ECD patients against 358 controls as detailed elsewhere (Cerván-Martín et al., 2025). We declared a positive finding when a given prioritized gene was found in the list of study-wide statistically significant genes of that study.

##### Phenotype-driven priority score

We used Exomiser v14.1.0, a phenotype-driven variant prioritization tool that integrates pathogenicity predictions with phenotype similarity scores derived from HPO annotations (Vestito et al., 2024), to rank of candidate disease genes in the WES data of ECD patients. Although Exomiser was designed for Mendelian disease diagnostics, it can also be applied to gene discovery to identify genes with convergent phenotypic relevance across patients. In a systematic benchmarking of nine germline variant prioritizers, it ranked best for top-1 diagnostic yield (Tosco-Herrera et al., 2022). Before the analysis, WES data of ECD patients were first filtered following Cooperstein et al. (2025) to remove likely false-positive variants: variants with GQ<20, heterozygous variants with a variant AF outside the 0.15–0.85 range, and symbolic alleles (ALT="*"). Then, Exomiser was run per sample using Orphanet-derived HPO terms for ECD as phenotypic input. Following the parameter optimization recommendations of Cooperstein et al. (2025), we configured Exomiser with: (i) hiPHIVE prioritization using human-only gene-phenotype associations; (ii) predictions from REVEL (Ioannidis et al., 2016), MVP (Qi et al., 2021), and AlphaMissense (Cheng et al., 2023) as variant pathogenicity score sources; and (iii) a maximum allele frequency threshold of 2.0%. Variant effect filters were applied to exclude non-coding and regulatory region variants (UTR, intronic, intergenic, upstream/downstream, and regulatory region variants), retaining only coding and splice-site consequences. The obtained Exomiser autosomal gene-level output files across all ECD patients were parsed to extract the ranking of each gene in each patient. Annotation was assessed across eleven rank thresholds (top 1–50, in steps of 5), counting a gene as detected if shown at or above the threshold in at least one patient of the cohort. We declared a positive finding when a given prioritized gene was detected as ranked by Exomiser in any of the lists (from top 1 to top 50) in at least one patient.

##### Integrated pathogenicity score

For each prioritized gene, we annotated the maximum severity of the missense variants observed across ECD patients. Specifically, we recorded whether any of the gene variants satisfied ≥1 of the following five damaging prediction criteria:

1. High impact: A variant was considered positive for this criterion if its CADD score exceeded the gene-specific Mutation Significance Cutoff (MSC) at the 95% confidence interval (CI) (Itan et al., 2016). The MSC is the lower bound of the 95% CI of CADD scores for known pathogenic variants of a given gene, providing a gene-calibrated threshold rather than a fixed genome-wide threshold for pathogenicity.
2. SIFT: A variant was considered positive for this criterion if it was annotated as deleterious (score ≤0.05) (lower scores indicate greater functional impact).
3. PolyPhen-2: A variant was considered positive for this criterion if it was annotated as probably damaging or had a score >0.85 (scores range from 0 to 1; higher scores indicate greater predicted damage).
4. AlphaMissense: A variant was considered positive for this criterion if it was annotated as pathogenic or had a score >0.564 (above the threshold separates likely pathogenic from ambiguous predictions).
5. MutationTaster: A variant was considered disease-relevant if it was classified as either A (*disease_causing_automatic*: the variant is already documented in ClinVar or HGMD as a confirmed disease mutation) or D (*disease_causing*: the variant is predicted to be likely pathogenic).

An integrated score was obtained for each gene representing the maximum number of the above criteria simultaneously satisfied by at least one variant across all patients. A score of 5 indicates that at least one variant meets all five criteria concurrently in a gene, while a score of 0 indicates that no variant meets any criterion in a gene. We declared a positive finding when the integrated pathogenicity score was ≥3 for a given prioritized gene.

#### Additional gene and variant-level annotations

To complement the biological information of prioritized genes, we used the additional following sources of annotations at gene- and variant-level.

At gene level, we retrieved the GDI v2 (Talouarn et al., 2026). Baseline tissue gene expression profiles were retrieved from the Open Targets Platform (Buniello et al., 2025), which provides median transcript expression values derived from GTEx bulk RNA-seq data, expressed as transcripts per million (TPM). For each prioritized gene and tissues with median expression ≥20 TPM were identified as enriched tissues, ranked by descending expression level; genes not reaching this threshold in any tissue were classified as having no enriched tissue. Finally, to evaluate the gene druggability, we queried the Drug–Gene Interaction Database (DGIdb v5.0) (Cannon et al., 2024). For each gene, we retrieved all drug–gene interactions and retained only those involving approved drugs. To focus on the strongest interactions, we then applied a 90th percentile threshold on the interaction score distribution per gene, retaining only drug–gene interactions scoring at or above this threshold.

At variant level, population gnomAD v4.1 allele frequency, ClinVar pathogenic classification, and the predicted amino acid change were annotated for the single most severe consequence transcript per variant-transcript pair according to Ensembl’s default hierarchy, prioritizing coding and canonical transcripts over non-coding and alternative ones.

### Supplementary Tables

**Supplementary Table 1.** Burden of rare missense variants (p-values) of the literature-extracted ECD-associated genes. This table includes association results to assess robustness from a null model testing synonymous variants and an orthogonal approach comparing the burden of missense variants in ECD cases against public genetic ancestry-matched controls.

| Gene | Missense<br>(COBT) | Synonymous<br>(COBT) | Missense compared to ancestry-matched controls<br>(SCoRe) |
|---|---|---|---|
| *ALK* | 0.304 | 0.764 | 0.314 |
| *ARAF* | NA | NA | NA |
| *ASXL1* | 0.741 | 0.741 | NA |
| *BRAF* | 0.446 | 0.252 | NA |
| *CALR* | 0.710 | 0.537 | NA |
| *CBL* | NA | NA | 0.669 |
| *CSF1R* | 0.682 | 0.270 | 1.000 |
| *DNMT3A* | 0.104 | 0.833 | 0.036 |
| *JAK2* | 0.135 | 0.617 | 0.696 |
| *KRAS* | NA | NA | NA |
| *MAP2K1* | 0.702 | 0.476 | NA |
| *NRAS* | NA | NA | NA |
| *PIK3CA* | 0.471 | 0.462 | 0.544 |
| *SETBP1* | 0.582 | 0.806 | NA |
| *SRSF2* | NA | NA | NA |
| *TET2* | 0.444 | 0.444 | 0.266 |
| *TP53* | 0.685 | 0.800 | NA |
| *ZRSR2* | NA | NA | NA |

NA: no results were returned for the gene as no missense variants were annotated in the ECD cohort and/or the selected ancestry-matched controls from the public repository.

**Supplementary Table 2. Experimental and trait-association annotations of prioritized genes.** The table is provided as a separate Excel file (.xlsx). **Gene**, gene symbol; **Distinct rare variants (n)**, count of distinct rare missense variants identified in ECD patients; **ECD carriers (n)**, count of ECD patients carrying at least one variant in the gene; **Orphanet rare diseases**, rare diseases from Orphanet sharing HPO keywords with ECD; **MouseKO**, mouse knockout phenotypes from the International Mouse Phenotyping Consortium sharing HPO keywords with ECD; **GWAS significant SNPs (n)**, count of SNPs surpassing the GEC-derived gene-level significance threshold in the ECD GWAS; **Molecular interactions with ECD genes**, experimentally determined interaction scores from STRING between each prioritized gene and the 18 known ECD-associated genes (*ALK, ARAF, ASXL1, BRAF, CALR, CBL, CSF1R, DNMT3A, JAK2, KRAS, MAP2K1, NRAS, PIK3CA, SETBP1, SRSF2, TET2, TP53 and ZRSR2*) (Ozkaya et al., 2018; Durham et al., 2019; Cohen-Aubart et al., 2021; Martínez-López et al., 2024; Pegoraro et al. 2026); **RNA-seq log_2_FC (adj. p-value)**, average log_2_ fold change and adjusted p-value from peripheral blood differential expression analysis (Cerván-Martín et al., 2025); **Exomiser phenotype-driven priority rank**, highest phenotype-driven ranking achieved across patients (top 1–50); **Max Integrated Pathogenicity Score**, maximum integrated pathogenicity score (0–5) representing the maximum number of criteria simultaneously satisfied by a single variant (CADD/MSC-95%, SIFT, PolyPhen-2, AlphaMissense, and MutationTaster); **GDI**, Gene Damage Index v2 score; **Open Targets tissue expression**, tissues with RNA expression ≥2,500 nTPM; **Drug-gene interactions**, approved drug–gene interactions from DGIdb scoring at or above the 90th percentile per gene. "NA" indicates no data available for the corresponding annotation source.

**Supplementary Table 3. Annotation of the missense variants found in the prioritized genes.** The table is provided as a separate Excel file (.xlsx). **Variant (chr:pos:ref:alt)**, genomic coordinates (chromosome:position:reference:alternate, GRCh37); **rsID**, dbSNP identifier; **Gene**, gene symbol; **Ensembl gene ID**, Ensembl gene identifier; **HGVSc**, HGVS coding-level notation (APPRIS principal transcript); **N_Het_Carriers**, number of distinct heterozygous carriers of the variant in the cohort; **N_Hom_Carriers**, number of distinct homozygous carriers of the variant in the cohort; **AF**, global allele frequency from the 1000 Genomes Project (Phase 3); **max AF**, maximum population allele frequency from any population of the 1000 Genomes Project (Phase 3); **MSC-95%**, gene-specific Mutation Significance Cutoff at the 95% confidence interval; **CADD_PHRED**, CADD v1.7 PHRED score; **High impact (CADD > MSC-95%)**, binary flag indicating whether the CADD score exceeds the gene-level MSC-95% threshold (YES/NO); **SIFT prediction (score)**, SIFT prediction and score (deleterious, ≤0.05; tolerated, >0.05); **PolyPhen prediction (score)**, PolyPhen-2 prediction and score (probably damaging, >0.85; possibly damaging, 0.85–0.15; benign, ≤0.15); **AlphaMissense prediction (score)**, AlphaMissense prediction and score (pathogenic, >0.564; ambiguous, 0.34–0.564; benign, <0.34); **MutationTaster**, MutationTaster 2 classification (A, disease-causing automatic; D, disease-causing; N, polymorphism; P, polymorphism automatic, I; Inconclusive); **Integrated pathogenicity score**, integrated pathogenicity score (0–5) representing the number of criteria simultaneously satisfied by a single variant (CADD/MSC-95%, SIFT, PolyPhen-2, AlphaMissense, MutationTaster); **ClinVar**, ClinVar clinical significance classification; **Exon (affected/total)**, affected exon number and total exon count of the APPRIS principal transcript; **HGVSp**, HGVS protein-level notation; **Codon change**, reference and alternate codon sequences. "NA" indicates no data available for the corresponding field.

### Supplementary Figure

**Figure S1:**
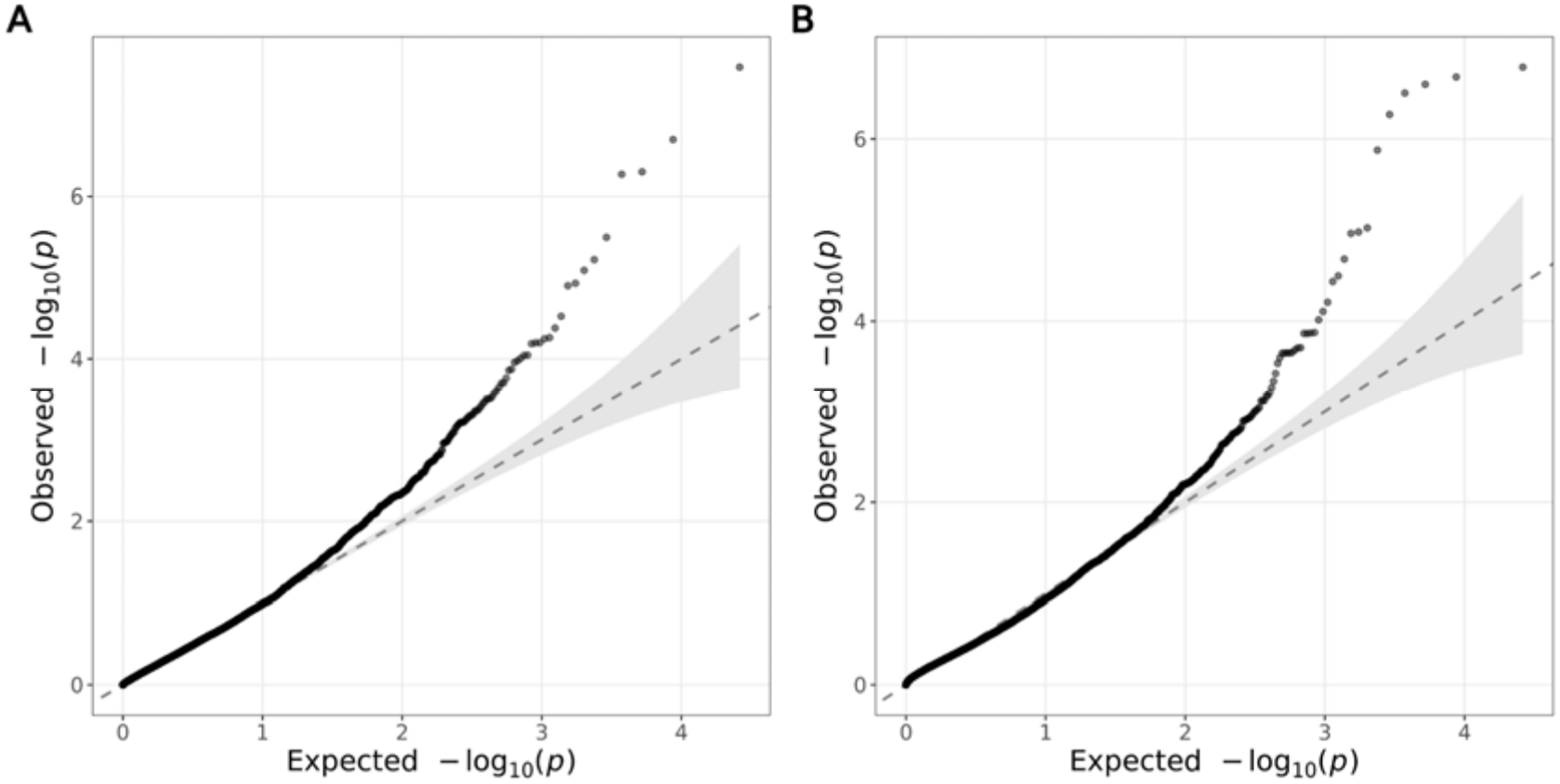
Quantile-Quantile (QQ) plots of p-values from COBT analyses of A) missense and B) synonymous variants in the ECD patient cohort. The QQ plots display the expected −log₁₀(*p*) on the x-axis against the observed −log₁₀(*p*) on the y-axis; the grey shaded region indicates the 95% confidence interval under the null hypothesis of no association.

